# Virtual reality relaxation and stress management for psychiatric wards: An iterative mixed-methods co-development study with patients, clinicians, and a health technology company

**DOI:** 10.64898/2026.12.08.26369669

**Authors:** Aileen O’Brien, Isabel Mark, Megan Cartier, Trudi Edginton, Ferose Rahman, Darren Bell, Rachel Simnett, Jared G Smith, Juliet Brown, Simon Riches

**Affiliations:** City St George’s University of London; South West London and St Georges Mental Health NHS Trust; South West London and St George's Mental Health NHS Trust; Simnett Consulting; Terapia Centre for Psychotherapy and Counselling; University of East London

**Keywords:** virtual reality, co-design, co-development, inpatient mental health, implementation, relaxation

## Abstract

**Background:** Virtual reality (VR) relaxation is increasingly explored as a low-cost, non-pharmacological option on mental health wards, but little is known about how such activities can be developed and implemented in these settings with the people who will use and deliver them. We report the co-development of a VR relaxation/ stress management activity for adult psychiatric inpatients.

**Methods:** This was a co-development and implementation study. Using an iterative co-design approach across two sequential phases on five NHS mental health wards in a London hospital, patients, ward clinicians and a VR design team (the industry partner) contributed to the refinement of the intervention. Stage One (six patients, six clinicians) identified usability, acceptability and implementation issues; the developers made changes in response, which were tested in Stage Two (nine further patients). Responses were gathered through observation, post-session patient interviews, and clinician interviews. Pre/post self-rated stress was collected as a preliminary indicator of acceptability.

**Results:** Stage One feedback led to eight changes, including a lighter headset that did not require internet access, a wider colour palette, a choice of experiences, revised start instructions and a paper-based rating cale. Patients mainly raised usability and acceptability issues, such as headset comfort, colour sensitivity and the gaze-based controls. Clinicians raised implementation and safety considerations, including case-by-case suitability, staffing, supervision and equipment management. There were no reported adverse events. Most patients reported lower stress after a single session, and clinicians were supportive of ward-based use subject to clinical sign-off.

**Conclusions:** Patients, clinicians and developers working together in short iterative cycles led to practical changes to both the product and the implementation approach. The activity was acceptable to patients, and there were no reported adverse events. The process produced recommendations for a further ward-based pilot.

## 1. Introduction

### Research questions

1. Can a VR relaxation/stress management activity be co-developed with patients, ward clinicians and a VR design team in an acute mental health setting, and how did this change the product and its implementation?
2. What usability, acceptability and design factors did patients identify?
3. What implementation, staffing and safeguarding considerations did clinicians identify?
4. Can inpatients use the activity safely, with minimal facilitation, and what preliminary signals of acceptability and self-rated stress change were observed?

Virtual reality (VR) is increasingly investigated as a therapeutic intervention across a range of clinical populations and as a tool for relaxation, distraction, and stress reduction. There is emerging evidence of its use to reduce perceived stress and promote relaxation in both clinical and non-clinical populations (Riches, Azevedo, et al., 2021; Riches, Jeyarajaguru, et al., 2023). It has been found to be feasible for people with even severe mental health conditions(Riches, Pisani, et al., 2021) and in acute settings(Mark et al., 2021) but usability and acceptability among adult inpatients with severe and enduring mental illness is understudied with limited take-up in NHS settings thus far.

Acute psychiatric wards can be challenging environments(Virtanen et al., 2018) and patient stress is frequently associated with violent incidents. Riches et al found in a VR pilot on acute wards that patients reported less stress, that corresponded, with a reduction in incidents (Riches, Nicholson, et al., 2023) .Other studies have found that acutely unwell patients who were offered VR found it to be a positive experience and were thankful to be offered a non-pharmacological option(Ilioudi et al., 2023, Pardini et al., 2024).

The immersive effect of VR may partly explain the positive reactions seen to date, but content of the experiences has varied. In mental health settings, VR can be used as part of a treatment programme, for example in behaviour therapy for phobias(Bell et al., 2024). Many of the interventions tried so far are calming nature-based ones which are commercially available (Riches, Nicholson, et al., 2023, Ilioudi et al., 2023).

This study investigates the use of an original VR experience that includes aspects of VR hypnotherapy, integrating traditional hypnotherapy techniques and immersive multisensory virtual environments. The theoretical basis of VR hypnotherapy lies in cognitive-behavioural and attentional theories, which suggest that focused attention and reduced external stimuli increase suggestibility and emotional engagement(Oakley & Halligan, 2013). VR appears to enhance relaxation by creating a highly immersive, multisensory experience that captures the user’s full attention (Riva et al., 2016).

The original hypnotherapy-informed VR experience was developed with City St George’s University of London, the company Phase Space (www.phasespace.co.uk) and healthcare students, and piloted with an independent group of medical students(O’Brien, Hutchinson, et al., 2024). The intervention underwent three rounds of user testing and interviews, to inform changes in design (Simnett R, 2024). The co-produced intervention was systematically evaluated in a mixed methods randomised control trial (RCT) comparing the experience in VR or a smartphone(O’Brien, Smith, et al., 2024).The findings revealed that both VR and Video participants reported statistically significant reductions in perceived stress levels at follow-up. Furthermore, immediate positive affective changes were greater in the VR than Video condition, with higher levels of immersion, which correlated with improved emotional outcomes.

In the same way that the end-users were involved in the development of the student app, it is important for a similar approach to be applied to modify it for patient use. Patient perspective is fundamental in both developing content and identifying practical challenges to implementation (Mummah et al., 2016). There are numerous potential practical challenges involved in introducing the experience to hospitals and clinical settings in general. For example; testing of the delivery is equally as important as the content and Health Care Professionals (HCPs) with clinical experience and expertise are well positioned to identify potential facilitators and barriers to the implementation of interventions. As such, the inclusion of both patients and staff in the co-development and implementation of digital interventions may improve engagement and adherence, as well as informing the content relevance of any programme(Yee et al., 2025).

This paper reports on the co-development of the application for use on adult psychiatric inpatient wards, based on findings from the original student-focussed design process. This study comprised iterative design research across two sequential stages (Stage One and Two), with the intention to surface usability issues and to gather qualitative and quantitative signals of acceptability and impact.

The research questions guiding Stage One were: (i) Can psychiatric inpatients use a VR headset and relaxation/stress management application safely and independently, or with minimal facilitation? (ii) What is the subjective and observed impact of a single VR relaxation/stress management session on self-reported stress and mood? (iii) What design, language and environmental factors influence acceptability and engagement? (iv) What practical, staffing and safeguarding considerations should shape a ward-based implementation pilot? (iv) Can the codesign model work in an acute mental health setting?

## 2. Methods

### 2.1 Design

This was an iterative mixed-methods usability and implementation design study. The immersive multisensory experience, seven minutes long, includes a voiceover, graphics, and music. Participants start the multisensory experience in an empty room, before entering a dark space with pulsating particles of light that increase in brightness, intensity and frequency, timed with pre-recorded audio suggestions to relax that synchronise with the breath. The experience ends with the user returning to the first room where they are grounded in the present moment before removing their headset.

Evaluation combined a brief pre/post self-report of stress measures with structured observation and informal semi-structured interviews after each VR session. Staff views were elicited via semi-structured interviews.

The two-phase structure allowed design changes in direct response to Stage One findings, which were further evaluated in Stage Two.

### 2.2 The activity

The VR experience is designed to facilitate rapid relaxation and emotional self-regulation, incorporating recognised stress management techniques. These are delivered via a voice-over created by a clinical hypnosis expert. The user starts in an empty room, moves into a dark space with pulsating particles, paced to encourage relaxation, and is then returned to the room and grounded in the present moment before removing the headset (See Image 1). It was originally developed and piloted with healthcare students at City St George’s, University of London and compared with a smartphone version in a randomised trial(O’Brien, Hutchinson, et al., 2024). It is positioned as a relaxation and stress management activity and not as a treatment or therapy.

### 2.3 Co-development process

Three stakeholder groups contributed to the development of the activity.

- **Patients** tried the activity and gave feedback on usability, comfort, content and acceptability.
- **Ward clinicians** (nurses, occupational therapists, activity coordinators and peer support workers) tried the activity and gave views on suitability, safety and the practicalities of ward-based delivery.
- **The Phase Space VR design team** made changes to the product in response to feedback and recommendations.

### 2.4 Setting and participants

Stage One took place on two adult inpatient wards at Southwest London and St George’s Mental Health NHS Trust, and Stage Two was conducted across three different adult inpatient wards.

#### Patients

Two consultant psychiatrists assessed whether patients were well enough to take part, and all eligible patients on the participating wards were approached. Inclusion criteria for participant recruitment were-age 18 to 70, current status as an inpatient on one of the selected wards and judged by a consultant psychiatrist to have capacity to consent to the study. Exclusion criteria were-presence of a pacemaker, epilepsy, or a history of being unable to tolerate VR.

#### Clinicians

Clinicians were healthcare professionals working on the participating wards, recruited according to shift patterns and availability.

### 2.5 Procedure

In Stage One, participants experienced a single fixed experience (“Calm”) using a Meta Quest headset. Individual sessions were used rather than a focus group style session. Sessions lasted 30 to 40 minutes including the seven-minute VR experience and were conducted face-to-face with a researcher and a note-taker present. Clinicians’ interviews were a mixture of in-person and remote sessions.

After Stage One, the following changes were made for Stage Two; a lighter Pico headset that did not require internet connection, a choice of three experiences (Calm, Balance and Sleep, differentiated by colour palette and voice-over content), a fuller preview of the experience before starting, and refined verbal instructions for the gaze-based start. In both stages, facilitators assisted with fitting and adjusting the headset and gave verbal instructions for starting the experience by gaze control. In Stage One, the previously standard facilitator prompt “nod your head down to find the pointer” was deliberately withheld to test the on-screen instructions alone. It was reinstated for Stage Two, with the wording refined between stages.

### 2.6 Data collection

#### Self-rated stress

Participants rated their stress from 1 (not at all stressed) to 10 (very stressed) immediately before and after the session. In Stage One the scale was administered verbally, however, because of comprehension difficulties, Stage Two used a paper-based visual analogue scale

#### Feedback

Facilitator observation notes, spontaneous comments during sessions, and brief semi-structured post-session interviews covered the content, comfort, coping strategies and views on future ward-based use. Clinicians gave their own reactions to the activity (that they had previously tried themselves) and their views on ward implementation in semi-structured interviews.

### 2.7 Analysis

Feedback from observation notes, spontaneous comments and post-session interviews was analysed using a pragmatic framework approach(Gale et al., 2013). One researcher (RS) coded the data, and a second researcher (JB) checked the coding. Patient feedback was coded against the Theoretical Framework of Acceptability (Sekhon et al., 2017). Differences in coding were resolved by discussion. The resulting themes are descriptive: they summarise feedback that mattered for design and implementation, and they are not an interpretive thematic analysis. Following the Person-Based Approach (Yardley et al., 2015), each issue was entered in a table of changes recording its source, the decision taken and the reason (Table One).

Feedback was summarised descriptively and grouped by topic (for example comfort, content, getting started and implementation) to identify issues that needed a design response, and each issue was recorded with the group that raised it and the resulting change. Representative quotations are included to illustrate the feedback.

Self-rated stress was tabulated descriptively (before, after and resulting change), and paired-sample *t*-tests were run in SPSS v16 as a preliminary indicator only.

### 2.8 Iterative design changes

After Stage 1, a 60-minute workshop session was held by the 5-person multi-disciplinary expert VR production team. Osborn’s brainstorming principles were used to ideate creative and technical solutions to the recommendations generated from the co-design process (Osborn, 1953). A feasibility impact matrix was used to prioritise ideas for development. Risks such as avoiding problematic screen hues and spectra were discussed and addressed. An iterative design and development process was used to create the new features. These were evaluated for usability, comfort and immersion in headsets by the wider expert team before the next phase of co-design with patients. Other similar modifications were made to the headset set-up to ensure ease of use, and to the recommended onboarding protocol to improve expectation setting before using the headset. The design changes took about three weeks to implement, between Stage One and Stage Two.

### 2.9 Ethical considerations

Ethical approval was provided by Cambridge Central REC and the HRA (Ref 25/EE/0097). A clinical safety report was approved by the Trust governance team prior to starting the study.

**Figure One.**
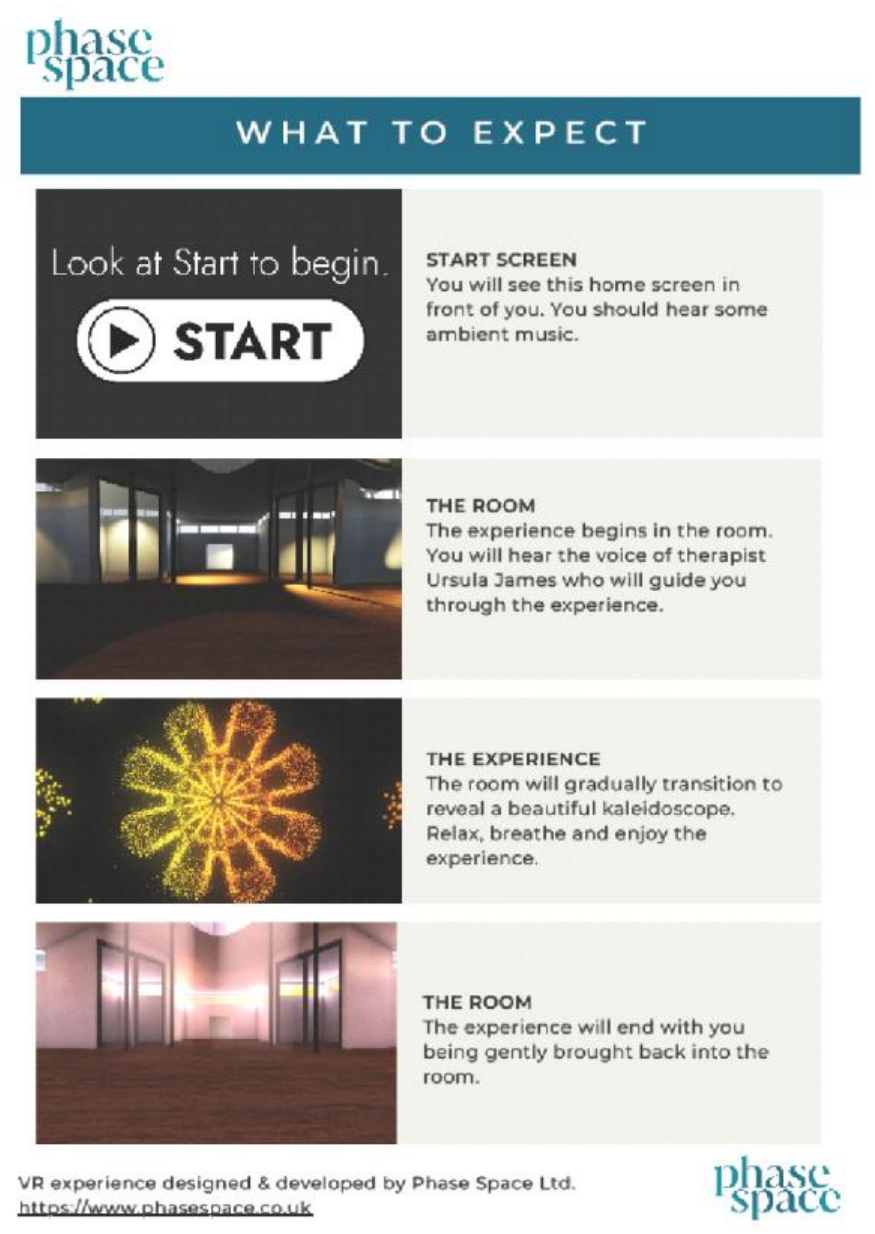

## 3 Results

### 3.1 Participants

Fifteen patients took part: six in Stage One and nine in Stage Two. Over both stages 20 patients were assessed by the Consultants as eligible to take part. Five patients declined.

Stage One patients (n = 6) were aged 18 to 65; four were male and two female, and they had diagnoses of schizophrenia (n = 3), bipolar disorder (n = 2) and depression (n = 1). Stage Two patients (n = 9) were aged 18 to 70; six were female and three male and they had diagnoses of paranoid schizophrenia (n = 5), depression (n = 2) and emotionally unstable personality disorder (n = 2). Six clinicians were interviewed in Stage 1; one charge nurse, two occupational therapists, one peer support worker and two activity coordinators. Two further clinicians agreed to take part but could not because of changes to their shift patterns.

Full characteristics of participating patients are described in Table 1.

**Table 1.** Study participants.

| **Characteristic** | **Category** | **n (%)** |
|---|---|---|
| **Stage One** |  |  |
| **Age (years)** | 18–30 | 2 (33.3) |
|  | 31–50 | 2 (33.3) |
|  | 51–65 | 2 (33.3) |
| **Sex** | Female | 2 (33.3) |
|  | Male | 4 (66.7) |
| **Diagnosis** | Schizophrenia | 3 (50.0) |
|  | Bipolar disorder | 2 (33.3) |
|  | Depression | 1 (16.7) |
| **Ethnicity** | White | 2 (33.3) |
|  | Asian | 2 (33.3) |
|  | Black | 2 (33.3) |
| **Total** |  | **6 (100)** |
| **Stage Two** |  |  |
| **Age (years)** | 18–30 | 4 (44.5) |
|  | 31–50 | 2 (22.2) |
|  | 51-70 | 3 (33.3) |
| **Sex** | Female | 6 (66.7) |
|  | Male | 3 (33.3) |
| **Ethnicity** | White | 4 (45.5) |
|  | Asian | 3 (33.3) |
|  | Black | 2 (22.2) |
| **Diagnosis** | Paranoid schizophrenia | 5 (55.6) |
|  | Depression | 2 (22.2) |
|  | EUPD | 2 (22.2) |
| **Total** |  | **9 (100)** |

### 3.2 Stage 1: patient feedback

Patient feedback was grouped under four themes drawn from the Theoretical Framework of Acceptability (Sekhon et al., 2017): ease of getting started (self-efficacy), comfort and effort (burden), content and sensory fit (affective attitude), and language and framing (ethicality). Safety observations are reported alongside. Themes are described below.

#### Getting started

The VR experience is started using ‘gaze control’. Two of six patients started the experience with no help at all. The other four initially asked the facilitator for help, with variants of “Do I click Start?” or “How do I start?” (this is common when users are presented with a new interface especially when they have a facilitator sitting next to them).

#### Comfort

Several participants, especially those who wore glasses, found the Quest headset uncomfortable. Some said the rubber surround made them too hot, and others found it too heavy.

#### Graphics and colour

Five of six participants responded positively to the graphics, with comments on the bold colours, animated shapes and a star scene that left one participant “wowed”. One participant had an aversive reaction to the colour orange, removed the headset early and did not want to continue. One suggested a more nature-based setting.

#### Voice-over

Reactions were mixed. Two found it well suited to the task and helpful for pacing their breathing. One referred to the voice as “madam”. One participant who hears voices at first said she would prefer no voice-over, but later said the experience could help distract her from her voices and reported that her voices stopped temporarily during the session. Another found the voice “soothing” but disliked the word “control” in the script, which led him to talk about feeling controlled by his medication.

#### Safety and session length

One participant stood up while seated on a sofa when the voice-over said to “look around the room”. Most felt the session length of about seven minutes was appropriate. All six said they could see themselves using VR again including the patient who had taken the headset off, and suggested a different voice-over, the option of no voice-over, and alternative colours and settings.

### 3.3 Stage 1: Clinicians feedback

Clinicians’ feedback was grouped under three themes: their own reactions to the activity (characteristics of individuals), suitability and design features such as the preview (intervention characteristics), and the, booking and equipment needs of ward-based delivery (inner setting).

#### Personal reactions to the experience

Four of the six clinicians enjoyed the experience and could see themselves using it again (“a great way to start the week”, “very calming”). Two disliked it; one removed the headset after about 1.5 minutes, and another found the voice-over sounded “A.I.” and felt “manipulated”. Clinicians needed little help starting. Two clinicians suggested a wider range of colours. One clinician member said the activity did not need to be called “hypnotherapy” as they felt this could be off-putting for some.

#### Suitability

All clinicians agreed it could be a suitable resource in principle, but three thought it would be unsuitable for acutely unwell patients and one raised concern about use by patients experiencing psychosis. However, two thought it might be particularly useful for people who hear voices. Most felt that suitability should be assessed case by case, and one suggested doctors/clinicians try it themselves first.

#### Delivery requirements

All clinicians said implementation would need substantial clinician time and commitment. Requirements they listed were a booking system, a patient suitability assessment, help with starting, supervision, a post-session check-in, and equipment cleaning and charging. Clinicians were divided on whether VR should be a “prescribed” intervention or an optional resource and noted a need for varied content to sustain interest on repeated use. They suggested that previewing the experience would help people identify problems before starting.

### 3.4 Changes made between stages

Table 2 shows how Stage One feedback led to changes, who raised each issue, and what happened in Stage 2.

**Table 2.** Co-development changes between Stage 1 and Stage 2.

|  | **Stage 1 feedback** | **Raised by** | **Change for Stage 2** | **Stage 2 outcome** |
|---|---|---|---|---|
| Headset | Meta Quest 2 headset too heavy and hot, discomfort for glasses wearers. Headset required internet access. | Patients and clinicians | Lighter more comfortable Pico Neo 3 headset that did not require internet access. | No comfort complaints recorded; no glasses issues; light excluded well |
| Colour palette | Aversive reaction to orange by one; colour sensitivity noted; request for wider colours | Patients and clinicians | Alternative blue/green palette | No negative colour comments |
| Choice of experience | Requests for alternative voice-over and settings and for different experiences | Patients | Choice of Calm, Balance and Sleep | Balance (n = 5) and Calm (n = 4) chosen; Sleep not chosen and seen as for bedtime-only |
| Start instructions | Most participants unsure how to start; verbal prompt had been withheld | Patients | Verbal prompt reinstated and refined; head movement and pointer discussed at the outset | Confusion persisted for some, but fewer than in Stage 1 |
| Stress scale | Verbal scale not understood by one participant | Researchers | Paper visual analogue scale | Better understood; one clarification needed |
| Preview | Clinicians’ reactions suggested a preview would help identify problems and set expectations | Clinicians | Fuller preview before starting | No participant removed the headset early |
| Ending | Clinicians suggested clearer confirmation of the end | Clinicians | Clearer in-app ending | Ending clear to almost all participants |
| Seated use | One participant stood up during the experience | Researchers | Explicit instruction that it is a seated experience | No incidents reported |

### 3.5 Stage 2: what changed and what did not

None of the participants reported a negative experience or removed the new PICO headset early, and no adverse events were recorded. All nine said they would like to use VR again, and that it should be available on the ward, and one repeatedly came back to ask for another turn.

#### What improved

There were no negative comments about the PICO headset during the main Stage Two sessions, participants appeared more comfortable than in Stage One, and there were no reported issues for glasses wearers. Graphics and colour drew the most consistently positive comments, for example “The shapes and the colours are healing,” and “The graphics were really cool; they helped a lot”. No participant reacted negatively to colour. The voice-over attracted little comment in Stage Two, apart from one participant who said he would have preferred a male voice. The session length of about seven minutes was again judged about right. Participants said the short tagline for each experience, rather than the colour, mainly guided their choice.

#### What persisted

Getting started remained a usability issue despite the reinstated and refined instruction: “Nod your head down to find the pointer”. This helped most participants, but a few took it to mean moving their head up and down continuously. No single wording fully resolved this across the two stages. However, it should be noted that gaze-based interaction was unfamiliar to most participants. The gaze-based interaction was developed and refined over hundreds of previous tests and chosen over hand controllers because those devices present major usability issues. One participant found the virtual room itself felt “clinical” and another asked for more choice of colour and room setting.

#### Framing and language

Pre-session information used the word “hypnotherapy”, which two patients reacted negatively to. This echoed the Stage 1 clinician’s comment that the activity did not need that label.

### 3.6 Preliminary signals

These data were collected to inform the design and should not be read as evidence of efficacy.

**Self-rated stress**. Table 3 shows individual ratings. In Stage 1, four of the five participants rated their stress lower after the session and one (P1, who did not appear to understand the question) rated it higher. One participant (P4) removed the headset early after an aversive reaction to orange and gave no post-session rating. The mean rating fell from 3.60 to 2.10 (mean reduction 1.50), t(4) = −1.98, p = .119, using the midpoint where a range was given.

**Table 3.** Self-rated stress before and after a single session.

| **Phase** | **Participant** | **Before** | **After** |
|---|---|---|---|
| A | P1 | 2 | 3 |
| A | P2 | 5 | 2.5 |
| A | P3 | 2 | 0.5 |
| A | P4 | 1 | no rating (removed headset) |
| A | P5 | 6 | 2.5 |
| A | P6 | 3 | 2 |
| B | P7 | 8.5 | 7.5 |
| B | P8 | 8 | 4.5 |
| B | P9 | 4 | 3 |
| B | P10 | 8 | 1.5 |
| B | P11 | 5 | 4 |
| B | P12 | 9 | 8 |
| B | P13 | 6.5 | 4.5 |
| B | P14 | 7 | 2 |
| B | P15 | 9 | 1 |

In Stage 2, all nine participants rated their stress lower after the session. The mean (SD) decreased from 7.22 (1.77) to 4.00 (2.47); mean (SD) reduction = 3.22 (2.69), *t*(8) = −3.59, *p* = .007.

#### Patient-reported experiences during use

Two participants, one in each phase, said their auditory hallucinations reduced temporarily while wearing the headset. The Stage Two participant said: “When I’m wearing the headset, I’m not seeing things in the real world, which can be upsetting… The voices try to pick up on things I don’t like. When I put on the headset it’s calming because there’s only a bit of the voices.” One participant said the headset helped him concentrate by blocking out distractions, and another said the clearly non-physical quality of the virtual environment helped him tell what was real, which he found reassuring. Participants also said, spontaneously, “It feels like I’m healing” and “I feel so relaxed… I want to be here forever”. One participant who arrived visibly anxious and avoided eye contact was observed making eye contact and engaging more with facilitators afterwards. These were unprompted and individual comments, and their meaning cannot be established from this study.

Several patients wondered whether VR could be built into their treatment plan, and one suggested it could replace night-time medication. We report this as how some patients viewed the activity, and not as a claim about its effects.

### 3.7 Implementation considerations

Taken together, patient and clinician feedback gave the following considerations for a ward-based pilot.

- **Suitability and onboarding**. Suitability should be assessed case by case with clinical sign-off. First-time users should be supported to start the experience by a facilitator and should be told that it is a seated experience and how to adjust the headset.
- **Clinician time and Training**. Clinicians were concerned about existing clinical pressures. A trained group of clinicians on each ward, with a named coordinator, was proposed, along with written facilitation guidance.
- **Access and location**. Many patients assumed the headset would be kept in an office and signed out, though some said it would only be useful to them if available on demand. Some patients preferred to use it alone in a private space, and some were only comfortable using it in their own room. Patients and clinicians favoured a “wellbeing space” and not a clinical space.
- **Timing**. Preferred times of day varied. Several Stage Two participants preferred the end of the day, associating VR with winding down.
- **Preview and framing**. A preview should be offered to both patients and clinicians, and materials should describe the activity as relaxation, avoiding the word “hypnotherapy”.

## 4. Discussion

Across two phases and fifteen patients, we found VR stress management and relaxation to be largely safe, well tolerated, and-on self-report and observational measures to be subjectively beneficial for adult psychiatric inpatients. This study indicates that a VR intervention can be co-designed and co-produced on psychiatric wards, working with patients and clinicians, and developed through an iterative process. Both groups identified needs and provided feedback, which directly informed design changes. All three groups-patients, healthcare professionals and the design team, worked collaboratively to refine both the experience itself and to develop practical solutions for its implementation. There was an iterative approach to design dimensions: negative reactions to the colours in Stage One led to a wider colour palette and choice of experience; headset comfort complaints in Stage One led to the switch to a lighter Pico headset; comprehension difficulties with a verbal stress scale in Stage One led to a paper-based scale that appeared better understood in Stage Two; and a clinician member’s observation in Stage One that the intervention did not need a ‘hypnotherapy’ label anticipated, almost exactly, a patient-reported problem with that same term in Stage Two. Birckhead (Birckhead et al., 2019) developed a methodological framework with input from an international working group to describe good practice in the design, implementation, analysis, interpretation, and communication of trials that develop and test VR. They defined “VR1” studies as those that focus on content development by working with patients and providers through principles of human-centred design. They stress the importance of user involvement, feedback and team collaboration. This study followed these principles, and both clinicians and patients engaged positively with the process.

However, not every issue was resolved by iteration. Minor usability issues around the gaze-based ‘Start’ interaction persisted across both phases despite successive changes to facilitator wording, suggesting that facilitator support - rather than improved instructions alone - will remain necessary for at least the first session. The team has employed extensive iteration on the gaze-based start in the co-development with students, to avoid having to provide controllers.

Design choices (colour palette breadth, and the specific language used to frame the intervention) seemed to have more of an influence on acceptability relative to more technical parameters such as session length, both of which were found broadly satisfactory in both phases. Clinician interviews surfaced a more mixed personal reaction to the technology than seen among patients, including two clinician members with negative experiences; this matters because clinician comfort and buy-in are themselves an implementation prerequisite, and the study suggests that clinicians, like patients, would benefit from a pre-session preview.

It is important to differentiate between focussed treatments delivered in VR (for example CBT) and more general calming experiences. Many of the VR experiences marketed as calming consist of nature-based scenes, designed to be viewed passively to aid relaxation. In this study, the experience is novel as it is a guided relaxation that incorporates stress management techniques and has been developed with the input of patients.

It is notable that these studies of VR relaxation in acute mental health settings tend to be longer than the one studied here(Riches, Nicholson, et al., 2023) - a strength of this experience is its length of only seven minutes. VR directs attention away from stressful stimuli and may allow people to mentally step away from environmental stressors, even briefly diverting attention from distressing sensations while also altering emotional responses to reduce anxiety and discomfort(Aliaksandr Marozau, 2025). This is especially relevant in the noisy and often chaotic acute mental health ward environment.

## 5. Limitations

- This was a small, non-randomised, study sample in one Trust, without a control or comparison condition, and no formal cross-phase statistical comparison was conducted. Highly selected patients had been judged as suitable for inclusion by consultants.
- Qualitative findings in both phases were derived from spontaneous comment and semi-structured interviews rather than a standardised interview protocol, and thematic analysis was therefore limited.
- As design research rather than a clinical trial, this study was not designed or powered to assess clinical efficacy.
- The group of patients in Stage Two seemed more unwell than in Stage One, with higher baseline stress scores.

## 6. Recommendations

The study design encompassed both iterative codesign of the application and identification of factors that would feed into a pilot of the modified intervention. These included practical recommendations for further evaluation in acute ward settings. A summary of recommendations can be seen in Table 4.

**Table 4.** Recommendations for further evaluation.

|  |
|---|
| • Plan for facilitator-supported onboarding for first-time users rather than relying on written instructions alone; despite iterative wording changes across both phases, gaze-based Start controls remained a barrier. |
| • Offer a pre-session preview to both patients and clinicians to set expectations |
| • Establish a trained group of clinicians on each ward rather than relying on a single individual, with one nominated overall coordinator (e.g. an Activities Coordinator). |
| • Develop written guidelines for clinicians facilitating VR sessions, and a communications and promotional plan to build clinicians and patient awareness. |
| • Explicitly state at the outset that the experience is seated |
| • Tell participants explicitly, at the outset, that they may adjust the headset for comfort during the session, since Stage 1 participants were reluctant to do so unaided. |
| • Establish a sign-out/booking system balancing security with on-demand access where possible. |
| • Present the intervention primarily as an optional 'treat' rather than a prescribed 'treatment,' while remaining responsive to patients and clinicians who relate to it in therapeutic terms. |
| • Suitable space |
| • Actively promote awareness of the resource among clinicians and patients, since observed intrinsic motivation to seek it out was consistently low across both phases; publicity materials such as posters are recommended. |
| • Move beyond one-off exposure to assess use and impact over time. |
| • Collect data on usage and individual experience via a simple paper-based comment card, and clinicians’ observed behavioural impact. |

## 7. Conclusion

This design study indicates that a VR relaxation application can be used, with facilitation, and with subjective benefit by adult psychiatric inpatients, including those with acute presentations, and that iterative refinement led to a positively received experience, with no adverse events observed. Stage 1 surfaced clear, actionable problems (colour sensitivity, headset comfort, scale comprehension, framing language, seated safety) that were directly addressed in Stage 2. Issues regarding staffing and framing considerations were identified through clinician interviews in both phases. Together these directly informed the design of an implementation pilot, which will assess sustained use with a more focussed quantitative and qualitative assessment of the effect of the experience and impact over time under real-world ward conditions.

## Data Availability

All data produced in the present study are available upon reasonable request to the authors

## Acknowledgements

The research team thanks the patients and clinicians of Phoenix, Burntwood and Jupiter wards and, Ward 2 and Ward 3 for their participation and time across both phases, and the consultant psychiatrists who supported patient screening and session facilitation. The Phase Space design team were Zillah Watson, Katie Grayson, Owain Rich and Russell Mulchansingh. Phase Space’s therapeutic advisor and the voiceovers were devised and recorded by Ursula James. Zaynah Shehraz provided expert by experience advice on the protocol and was part of the grant application.

## Contribution statement

Conceptualisation-AOB, IM, MC, TE, FR, RS, SR, DB, FR

Data acquisition-MC, RS, JB, AOB, FR, DB

Data analysis-MC, AOB, TE, RS, JGS

Drafting manuscript-AOB, MC, SR, TE, IM, JGS

Critical Revision-AOB, SR, TE, IM, RS, JGS

Final approval-All authors

## Patient and public involvement

An expert by experience (ZS) was involved in the design of the project and an applicant on the grant proposal. Patients and the public were involved in this study through its co-development design. Patients who were current adult inpatients on five NHS mental health wards, together with ward clinicians, gave structured feedback on a VR relaxation experience over two sequential stages. Their views directly shaped the product and the way it was implemented. The patients’ contributions are reported in the Results, including which changes arose from which feedback.

## References

Aliaksandr Marozau, B. K. T. K. P. Z. W. S. A. K. W. K. (2025). Towards Effective Immersive Technologies in Medicine: Potential and Future Applications based on VR, AR, XR and AI solutions. Human-Computer Interaction.

Bell, I. H., Pot-Kolder, R., Rizzo, A., Rus-Calafell, M., Cardi, V., Cella, M., Ward, T., Riches, S., Reinoso, M., Thompson, A., Alvarez-Jimenez, M., & Valmaggia, L. (2024). Advances in the use of virtual reality to treat mental health conditions. In Nature Reviews Psychology (Vol. 3, Number 8). 10.1038/s44159-024-00334-9

Birckhead, B., Khalil, C., Liu, X., Conovitz, S., Rizzo, A., Danovitch, I., Bullock, K., & Spiegel, B. (2019). Recommendations for Methodology of Virtual Reality Clinical Trials in Health Care by an International Working Group: Iterative Study. JMIR Mental Health, 6(1), e11973. 10.2196/11973

Gale, N. K., Heath, G., Cameron, E., Rashid, S., & Redwood, S. (2013). Using the framework method for the analysis of qualitative data in multi-disciplinary health research. BMC Medical Research Methodology, 13(1), 117. 10.1186/1471-2288-13-117

Ilioudi, M., Lindner, P., Ali, L., Wallström, S., Thunström, A. O., Ioannou, M., Anving, N., Johansson, V., Hamilton, W., Falk, Ö., & Steingrimsson, S. (2023). Physical Versus Virtual Reality-Based Calm Rooms for Psychiatric Inpatients: Quasi-Randomized Trial. J. Med. Internet Res., 25, e42365.

Mark, I., Bell, D., Kirsh, L., & O’Brien, A. (2021). The use of virtual reality in a psychiatric intensive care unit: a pilot study. J. Psychiatr. Intensiv. Care, 17(2).

Oakley, D. A., & Halligan, P. W. (2013). Hypnotic suggestion: Opportunities for cognitive neuroscience. In Nature Reviews Neuroscience (Vol. 14, Number 8). 10.1038/nrn3538

O’Brien, A., Hutchinson, J., Bin Fauzi, N., Abbott, M., Railton, J., Bell, D., White, S., Smith, J., & Riches, S. (2024). Virtual reality hypnotherapy for healthcare students: a feasibility trial. Mental Health and Digital Technologies, 1(2). 10.1108/mhdt-01-2024-0005

O’Brien, A., Smith, J., Mantovani, N., White, S., Riches, S., Bell, D., Abbott, M., Collisson, A., & Edginton, T. (2024). A Controlled Trial of a Virtual Reality Experience to support wellbeing in Healthcare Students. 10.31234/osf.io/9jgp2

Osborn Applied Imagination: Principles and Procedures of Creative Thinking. New York: Scribner, 1953.

Pardini, S., Kim, S., de Jesus Jr, B., Lopes, M. K. S., Leggett, K., Falk, T. H., Smith, C., & Appel, L. (2024). SafeVRwards: Designing a complementary virtual reality module to the Safewards framework intended to relax and manage conflict in mental health wards. BMJ Open Qual, 13(2).

Riches, S., Azevedo, L., Bird, L., & Pisani Sara and Valmaggia, L. (2021). Virtual reality relaxation for the general population: a systematic review. Soc. Psychiatry Psychiatr. Epidemiol., 56(10), 1707–1727.

Riches, S., Jeyarajaguru, P., Taylor, L., Fialho, C., Little, J., Ahmed, L., O’Brien, A., van Driel, C., Veling, W., & Valmaggia, L. (2023). Virtual reality relaxation for people with mental health conditions: a systematic review. Soc. Psychiatry Psychiatr. Epidemiol., 58(7), 989–1007.

Riches, S., Nicholson, S. L., Fialho, C., Little, J., Ahmed, L., McIntosh, H., Kaleva, I., Sandford, T., Cockburn, R., Odoi, C., Azevedo, L., Vasile, R., Payne-Gill, J., Fisher, H. L., van Driel, C., Veling, W., Valmaggia, L., & Rumball, F. (2023). Integrating a virtual reality relaxation clinic within acute psychiatric services: A pilot study. Psychiatry Research, 329, 115477. 10.1016/J.PSYCHRES.2023.115477

Riches, S., Pisani, S., Bird, L., Rus-Calafell, M., Garety, P., & Valmaggia, L. (2021). Virtual reality-based assessment and treatment of social functioning impairments in psychosis: a systematic review. Int. Rev. Psychiatry, 33(3), 337–362.

Riva, G., Baños, R. M., Botella, C., Mantovani, F., & Gaggioli, A. (2016). Transforming Experience: The Potential of Augmented Reality and Virtual Reality for Enhancing Personal and Clinical Change. Frontiers in Psychiatry, 7. 10.3389/fpsyt.2016.00164

Sekhon, M., Cartwright, M., & Francis, J. J. (2017). Acceptability of healthcare interventions: an overview of reviews and development of a theoretical framework. BMC Health Services Research, 17(1), 88. 10.1186/s12913-017-2031-8

Simnett R. (2024). Developing VR for stress relief using a co-design process. (Poster, Metaverse Conference). https://zenodo.org/records/10993751. (Poster, Metaverse Conference).

Virtanen, M., Vahtera, J., Batty, G. D., Tuisku, K., Pentti, J., Oksanen, T., Salo, P., Ahola, K., & Kivimäki, M. (2018). Overcrowding in psychiatric wards and physical assaults on staff: data-linked longitudinal study. The British Journal of Psychiatry, 198(2), 149–155. 10.1192/bjp.bp.110.082388

Yardley, L., Morrison, L., Bradbury, K., & Muller, I. (2015). The Person-Based Approach to Intervention Development: Application to Digital Health-Related Behavior Change Interventions. Journal of Medical Internet Research, 17(1), e30. 10.2196/jmir.4055

Yee, J., Matheson, H., Bogie, B. J. M., Perron, É. Du, Thérond, A., Charest, M., van Driel, C., Goyette, M., Lei, Y. T., Noël, C., Ariaratnam, K., Collins, G., Gorman, C., Cretu, A. M., Tremblay, S., Rivard, M. C., Cullwick, C., Morris, C., Attwood, D. G., … Guimond, S. (2025). Cognitive Remediation for Psychosis in Virtual Reality (ThinkTactic VR): Qualitative, Iterative, and User-Centered Co-development Study. JMIR Mental Health, 12. 10.2196/69359

